# A Rapid, Sensitive, and Field-Deployable Method for Detecting Avian Influenza Virus in Wastewater

**DOI:** 10.64898/2026.12.11.26370228

**Authors:** Eva Myšková, Tomáš Tyml, Nigel J. Mouncey, Frederik Schulz

**Affiliations:** DOE Joint Genome Institute, Lawrence Berkeley National Laboratory, Berkeley, CA, USA

## Abstract

Rapid detection of avian influenza virus in environmental samples could expand surveillance capabilities, particularly in settings where access to centralized laboratory testing is limited. Wastewater pathogen detection can support monitoring of zoonotic viruses, but limited laboratory infrastructure can restrict its broad use. We evaluated a portable, cartridge-based reverse transcription loop-mediated isothermal amplification (RT-LAMP) assay using a single wastewater grab sample spiked with synthetic H5N1 RNA and compared its performance with RT-qPCR. Both methods detected H5 at concentrations down to 600 copies/µL in the original spiked wastewater. The RT-LAMP workflow required approximately one hour without separate RNA extraction, compared with over 3 hours from sample to result for RT-qPCR; there are additional time savings for testing “at the point of collection” because transit time to the laboratory is eliminated. These findings support further evaluation of the assay for rapid environmental screening as a complement to laboratory-based surveillance.

## Introduction

Wastewater surveillance provides a means of monitoring pathogens at the population level. Pathogens from local outbreaks can be found at early stages, and trends in populations can be monitored. Resulting data can complement clinical surveillance without relying on individual diagnostic testing (Grassly et al., 2025; Parkins et al., 2024; Sakkos et al., 2026). Surveillance of wastewater and other environmental water sources can also detect zoonotic viral RNA, including contributions from animal sources (Leifels et al., 2022).

A prominent example is highly pathogenic avian influenza A (H5N1), which continues to spread among wild birds (Xie et al., 2023) and causes outbreaks in poultry (Youk et al., 2023). H5N1 infections have also been reported in a broad range of mammals (Plaza et al., 2024), including livestock in backyard or smallholder settings (Ly, 2024) and large-scale production systems (Caserta et al., 2024), as well as sporadically in humans (Garg et al., 2025). These infections highlight the public health threat posed by H5N1 and the need for additional ways to monitor its spread. Yet limited resources and infrastructure can make environmental surveillance difficult, particularly in communities without centralized sewerage and at remote sites frequented by wildlife (Shaw et al., 2023). Testing in these settings requires methods that can be used independently of centralized laboratories with relatively little specialized training.

Here, we evaluated a portable and field-deployable reverse transcription loop-mediated isothermal amplification (RT-LAMP) method for detecting avian influenza virus RNA in wastewater spiked with synthetic RNA, comparing its detection performance and testing time with RT-qPCR.

## Methods

### Wastewater sample and synthetic RNA standard

An untreated raw sewage grab sample was collected at the East Bay Municipal Utility District (EBMUD) main wastewater treatment plant in Oakland, CA, USA, on September 17, 2024, flash-frozen, and stored at −80 °C until analysis. For spike-in experiments, we used the synthetic RNA standard VR-3436SD (American Type Culture Collection, Manassas, VA, USA), which comprises Construct A (HA and NP genes) and Construct B (NA, M1/M2, and NEP/NS1 genes) of the H5N1 strain A/white-tailed eagle/Japan/OU-1/2022. Wastewater and nuclease-free water (Growcells, Irvine, CA, USA) were spiked at seven concentrations in a serial dilution series from 6 × 10^5^ (T1) to 6 × 10^−1^ (T7) copies/µL. Spiked nuclease-free water served as a reference condition, and unspiked wastewater as a negative control.

### RT-LAMP detection

Influenza A and H5 targets were detected with the Alveo Sense Poultry Avian Influenza Test Type A H5 H9 (Alveo Technologies, Alameda, CA, USA), a cartridge-based multiplex test that uses RT-LAMP to detect influenza A virus and the H5 and H9 subtypes directly, without RNA extraction (Coopersmith et al., 2025). We followed the manufacturer’s protocol with one change: Buffer 1 was omitted to avoid diluting the sample. Samples were passed through a 5 µm syringe filter, 500 µL of the filtrate was mixed with Buffer 2, and 400 µL of this mixture was loaded into the cartridge.

### RT-qPCR and data analysis

For comparison, wastewater samples were also tested by RT-qPCR for H5 and influenza A (FluA; M1). RNA was extracted from 100 µL aliquots of samples T3–T7 using the ReliaPrep RNA kit (Promega, Madison, WI, USA) according to the manufacturer’s protocol. H5 and M1 were amplified separately in 10 µL reactions containing 2 µL of extracted RNA, 1× PrimeTime One-Step Master Mix (Integrated DNA Technologies, Coralville, IA, USA), and assay-specific primers and probes. The H5 assay used the Avian Influenza Type A H5 primer/probe mix at 1× (Integrated DNA Technologies). The M1 assay used primers IAV-M1-F and IAV-M1.1-R (0.5 µM each) and probe IAV-M1-Cy5 (0.3 µM) (Hoffmann et al., 2016). Cycling consisted of reverse transcription at 50 °C for 15 min and initial denaturation at 95 °C for 3 min, followed by 44 cycles of 95 °C for 15 s and annealing/extension for 30 s at 60 °C (H5) or 58 °C (M1), with fluorescence read at the end of each cycle. Each run included a no-reverse-transcriptase control and a PCR negative control. Reactions were run on a Bio-Rad CFX384 system and analyzed with CFX Maestro software (Bio-Rad, Hercules, CA, USA). Copy numbers were calculated from standard curves of tenfold serial dilutions of VR-3436SD. All samples were processed in technical triplicates. Samples were considered positive at a cycle threshold (Ct) ≤ 37 for RT-qPCR and a time to result (TTR) ≤ 37 min for RT-LAMP. For both methods, the lowest detected concentrations were reported as the nominal synthetic RNA concentrations in the original spiked samples (copies/µL).

## Results and discussion

Both RT-LAMP and RT-qPCR detected H5 in spiked wastewater down to 600 copies/µL (T4; Fig. 1). For the influenza A marker (FluA; M1), RT-qPCR detected RNA down to 60 copies/µL (T5), whereas RT-LAMP detected it only down to 6,000 copies/µL (T3). Both methods produced positive H5 results at the same lowest tested concentration, whereas RT-qPCR detected lower concentrations of FluA (Fig. 1).

**Fig. 1.**
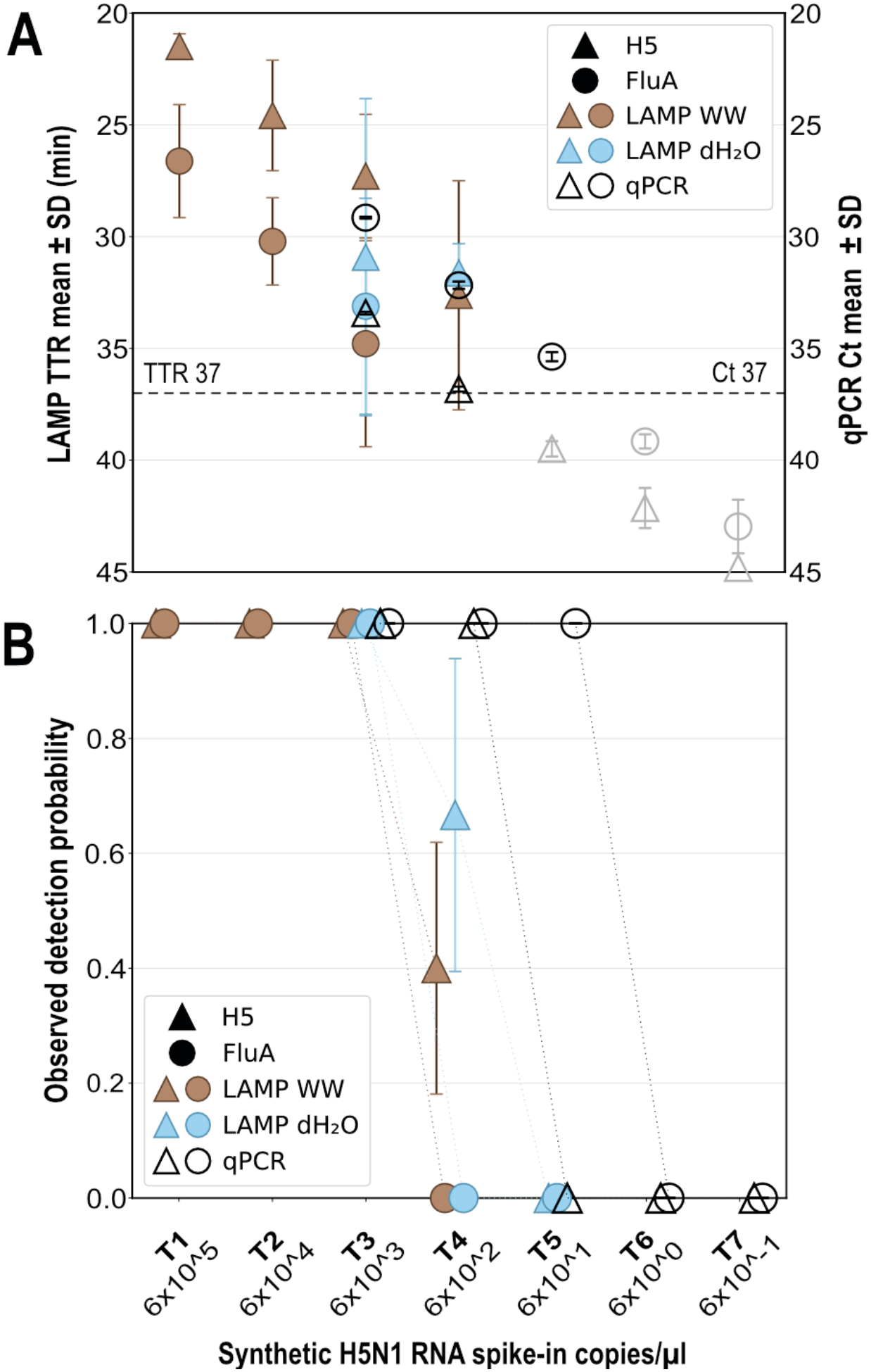
Performance comparison of the RT-LAMP and RT-qPCR assays for detection of H5 and influenza A (FluA) markers across a synthetic RNA spike-in dilution series. (A) Mean RT-LAMP time to result (TTR, min; left y-axis) and RT-qPCR cycle threshold (Ct; right y-axis) for H5 (triangles) and FluA (circles) across seven tenfold dilutions of synthetic spike-ins (T1–T7; 6×10^5^–6×10^−1^ copies/µL). Concentrations refer to the original spiked samples before processing. The horizontal dashed line indicates the RT-LAMP and RT-qPCR positivity cutoff (TTR = 37 and Ct = 37, respectively). (B) Detection rate for H5 (triangles) and FluA (circles) across the dilution series, calculated as the number of positive replicates divided by the total number tested and expressed on a scale from 0 to 1. Error bars indicate standard deviations in A and standard errors in B.

The lowest detected concentrations in wastewater were similar to those in nuclease-free water (Fig. 1B). These observations demonstrate successful detection of synthetic RNA in the tested wastewater sample without separate RNA extraction. The cartridge-based assay was previously validated on poultry swab samples (Coopersmith et al., 2025). Our results extend it to synthetic RNA in wastewater and add to earlier work on RT-LAMP detection of viruses in environmental water (Hayes et al., 2025).

The RT-LAMP workflow took about 1 h in total and required no RNA extraction, whereas RT-qPCR required RNA extraction and took about 3.5 h from sample to result. For H5, both methods produced positive results at the same lowest tested concentration, but this does not establish equivalent sensitivity. The shorter workflow could facilitate screening at sites with limited access to laboratory testing. Animal-associated H5 gene sequence has previously been detected in municipal wastewater using PCR-based assays and hybrid-capture sequencing (Louis et al., 2024; Tisza et al., 2024; Wolfe et al., 2024). However, detecting H5 alone does not confirm the H5N1 subtype. We tested only synthetic RNA spiked into a single wastewater grab sample, so naturally contaminated wastewater and on-site testing still need to be evaluated. Even so, our results make the assay a highly promising candidate for further development as a rapid tool for pathogen detection in wastewater.

## Declaration of generative AI and AI-assisted technologies in the manuscript preparation process

The authors used Anthropic’s Claude-Sonnet 5.5 and OpenAI Sol 6.1 for proofreading. After using AI tools, the authors reviewed and edited the content as needed and are taking full responsibility for the article.

## Author contributions

Myšková Eva: Writing – Original Draft, Methodology, Investigation, Formal Analysis, Data curation, Visualization. Tyml Tomáš: Writing – Original Draft, Methodology, Investigation, Formal Analysis, Data curation, Resources, Visualization. Mouncey Nigel: Writing – review & editing, Resources, Funding acquisition. Schulz Frederik: Writing – review & editing, Supervision, Resources, Funding acquisition.

## Acknowledgments

The authors are thankful to the Alveo Technologies company for donating the Alveo Sense portable analyzer and part of the single-use test cartridges and reaction chemistry. The authors are also grateful to East Bay Municipal Utility District for providing the wastewater sample.

## Data availability

Data will be made available on request.

